# Exploring the drivers of English pre-registration nursing, midwifery and allied health profession curricula modernisation: A reflexive thematic analysis

**DOI:** 10.64898/2026.12.03.26369572

**Authors:** John Downey, Marius Varga, Mandie Koroi, Pamela Rae, Graham Williamson, Elena Golder

## Abstract

**Background:** The current model of healthcare in high-income countries is unsustainable. Pressing societal issues including an ageing population, workforce shortages, and an increasing prevalence of multimorbidity requires radical healthcare transformation. Many countries, including England, have recently published seminal strategies committing to a preventive, community-first, and digitally enabled system. The realisation of these plans will be contingent on the workforce, but little is known about the drivers of curricula change to ensure modernisation. The aim was to explore the influencing factors of curricula innovation and the current preparedness of English nursing, midwifery, and allied health professional pre-registration curricula to mobilise future fit policy commitments.

**Methods:** A reflexive thematic analysis was undertaken on data gathered from semi-structured (n=31) interviews with programme leaders, or those with programme design responsibility, from English universities. Participants were purposively sampled due to their role and respondents opted in by providing their email on an independent survey about the current curricula.

**Results:** The analysis generated four themes: shaping current and developing professional identity; the challenges in higher education; (mis)alignment of dominant views; and placement, process and regulation. Together, these capture the complex interplay between professional expectations, institutional capacity, healthcare service readiness, regulatory requirements and placement opportunities in shaping curriculum development and learning experiences. Within these constraining pillars, educators described examples of creative collaboration between education providers and practice partners to enable future-facing learning.

**Conclusion:** Curriculum change depends on relationships between universities, regulators and practice settings, as well as the resources and processes that make new learning possible. The findings also suggest that helping graduates develop the ability to respond to evolving professional roles requires an emphasis on capabilities such as judgement, adaptability and critical thinking across different care settings, alongside the knowledge and skills needed for specific tasks.

## Introduction

Globally, the burden of major long-term conditions continues to rise with multiple associated chronic issues, earlier exposure to risk factors, improved survival and prolonged life lived in poor health, exposing the insufficiency of current healthcare models (Santulli, 2026; Zhang et al., 2026).

In England, the NHS 10 Year Health Plan described three shifts intended to change where and how care is delivered, aiming to address pressing issues, namely a shift from hospital to community, from analogue to digital and from sickness to prevention. The plan also committed to overhauling education and training to prepare the workforce for these changes (Department of Health and Social Care, 2025). Despite the widespread need for health education and leadership reform, little attention has been placed on the process of healthcare transformation, and gaps remain in digital literacy, change management and the systems thinking needed to mobilise necessary modernisation (Tsekouropoulos et al., 2025).

No single profession can address the pressing challenges to healthcare. Nursing, midwifery, and allied health professions are the largest group that could provide the multidisciplinary teams needed to mobilise preventative, proactive and lifespan approaches to healthcare. Despite a maturing field, policy and guidelines remain partially realised due to inadequate training, the burden of acute care, subpar remuneration for prevention and inadequate preparedness of the workforce (Bäck et al., 2026).

Higher education programmes supply the graduates and leaders of the future, shaping the distribution, and importantly the readiness, of the workforce to realise key transformation targets (Cometto & Witter, 2013). Internationally, literature has shown the immaturity of health profession education in relation to a future-fit healthcare. In Australia, there is a notable gap between the need for allied health professions to move beyond biomedical-dominated training and be better prepared for place-based public health (Dalton et al., 2023). In the United Kingdom, authors have corroborated the need for empirical curricula reform data, as intensive calls for reform are not bolstered by understanding how this can occur. The team also highlighted the pressing regulatory and prevailing trends, which are adult-centric, medicalised views of nursing which hinder innovation (Fisher et al., 2025). Likewise, in Canada and the Middle East, authors have highlighted the need to better equip nursing graduates with experiences that bolster their digital and data competence and relational inquiry to help decolonise curriculum redesign which is fundamental to a future fit workforce (Abuhammad, 2026; Wahid, 2026).

Understanding preparedness therefore involves examining both curriculum content and the conditions that enable students to encounter and make sense of changing practice. The current research aimed to explore educators’ experiences and interpretations behind curriculum development, delivery and drivers of change.

## Methods

### Research approach

A constructionist perspective underpinned a qualitative design reported as per the Standards for Reporting Qualitative Research (O’Brien et al. 2014). The interest moved beyond individual sense-making to understand how participants constructed their experiences. In line with the assumptions of reflexive thematic analysis, the research required building interpretive stories and uniting meaning rather than summarising topics (Braun & Clarke 2021). Educators have lived experience related to the completeness of curricula, the contextual information pertinent to curricula innovation, and are embedded in the socioecological climate in which it is designed, delivered, and engaged with. To answer the research question, there was a need to evoke their perspectives and interpret their accounts.

### Reflexivity

The research team were all active members of the data analysis and are from a range of backgrounds (public health, nursing, digital design, osteopathy, psychology) with varying levels of qualitative experience. All team members also have experience as educators creating presuppositions about curricula innovation. JD and EG conducted the interviews whilst the whole team contributed to the analysis planning and data analysis. Regular analytic meetings and the use of linked analytic memos provided prompts to avoid blind spots and encourage the consideration of multiple viewpoints (Trainor & Bundon, 2021).

### Study setting

The study reported here formed part of a wider mixed-methods project examining the content of, and priority given to, the three shift areas within pre-registration curricula across nursing, midwifery and allied health professions in England. The research was born out of a local desire from stakeholders to understand the national status quo of pre-registration healthcare curricula.

### Sampling strategy

Purposive sampling was used to target English nursing, midwifery and allied health profession pre-registration programmes. Specifically, programme and/or module leaders were the intended respondents. All participants opted in via a survey and were followed up via email on two separate occasions. The sample diversity was considered and underrepresented groups were more heavily targeted as the research advanced. As the interviews progressed, recurring conversations became apparent. Recruitment closed as the interviewers agreed there was sufficient richness and depth to develop meaningful themes, in addition to practical constraints (Braun & Clarke, 2019).

### Ethics

Ethical clearance was granted by the Plymouth University Faculty of Health Staff Research Ethics and Integrity Committee (ID: 6650). All data collection was overt, and participation was voluntary. Informed written consent was collected prior to interviewing and re-checked at the start of each interview. Participants were free to withdraw data until data analysis had taken place. All data were held in accordance with legal requirements and university procedures, which restricted the data to internal servers, approved software, and named team members.

### Data collection methods

Semi-structured interviews (*n* = 31; 48 ± 10 mins) were undertaken through Microsoft Teams (Jan-June 2026). Once participants responded to the email, a convenient time was agreed to conduct the interview. The interview style was open-ended and flexible guided by a topic guide (see Supplementary File 1). The topic guide was revised after EG and JD had both done two interviews. Some questions were redundant and were removed in subsequent interviews. The questioning explored the factors impacting the creation of discourses, which created a reflexive space for both the interviewee and interviewer.

### Data analysis and quality procedures

All interviews were recorded and transcribed verbatim through the Microsoft Teams auto-record feature. Once the videos were used to check the accuracy of the transcriptions, familiarisation, and to help with initial coding, they were deleted. Any names of people, places, and institutions were pseudo-anonymised. Addressing inaccuracies in the transcripts was only done where data pertained to the research question.

Prior to immersion in the data, multiple meetings were held to discuss viewpoints and assumptions. PR generated a draft protocol based on the writing of Braun and Clarke (2021), and shared practices were agreed. Centrally, this involved the stages of reflexive thematic analysis and how data would be coded, the role of/mechanism for individual reflexivity when coding, and the function of linked memos as an analytical tool. Memos were used as a record of how interpretations were made and to provide probes for collective reflexivity and synthesis across the team.

Each research team member was allocated a portion of interviews and uploaded the transcripts to NVivo 14. A researcher journal was used recursively throughout the analysis, documenting how recent and past experiences, biography, and thoughts and feelings influenced interpretations and decisions when exploring participants’ experiences. Each team member listened to four interviews with the transcripts and then re-read the transcripts to consider the participants’ worldviews. The reflexive journal was used to consider the potential meanings and patterns within the narratives, note pertinent passages of text and to document reflexive accounts of how the researcher team arrived at decisions. The team then met to discuss common initial threads, articulate concerns and thoughts, and act as critical friends to bring new perspectives into the coding phase.

The next step was to generate codes which involved line-by-line reading of the transcripts, allocating semantic or latent labels for text, ongoing reflexive accounts in the journal and issuing analytic memos which provided a patchwork of commonalities across interviews and interpretations about meanings. Two days were then spent collectively to discuss labels, impressions on the data, and emerging analytical patterns across the team. This involved using large sheets of printouts, cut-out codes and Obsidian to curate broader themes, encompassing how codes interlink. When themes were woven together, a reflexive space was held to consider perspectives on themes, central organising concepts, and diversity of viewpoints, which were considered when returning to the remaining interviews to repeat the process.

## Results

The participants were oversampled from the Southwest of England (26%), and there was an equal distribution across the rest of the regions. However, the East Midlands was not represented. Arts therapies, prosthetics/orthotics and orthoptist educators did not contribute to the interviews. Table 1 provides an overview of the participants.

**Table 1.** Spread of healthcare professions who took part in the interviews.

| **Profession** | **Count** |
|---|---|
| Nursing | 14 |
| Midwifery | 3 |
| Occupational therapy | 3 |
| Dietetics | 2 |
| Radiography | 2 |
| Speech and language therapy | 2 |
| Operating department practice | 1 |
| Osteopathy | 1 |
| Paramedicine | 1 |
| Physiotherapy | 1 |
| Podiatry | 1 |

Six subthemes interacted across and within four distinct central themes (Table 2). The ability to innovate and preparedness of the pre-registration curricula, is influenced by placement settings, pedagogy practices and processes, the educator staff, the students, the healthcare system, and the regulatory and higher education climate. Regardless of profession, complex interactions of the subthemes were seen across areas including shaping current and developing professional identity, the challenges confronting higher education, (mis)alignment between dominant views and placement, process and regulation.

**Table 2.** A consolidated overview of the data themes.

| **Central themes** | **Subthemes** |
|---|---|
| Shaping current and developing professional identity | Placement settings |
| The state of higher education | Pedagogy practices and processes |
| (Mis)alignment of dominant views | Educator staff |
| Placement, process, and regulation | Students |
|  | Healthcare systems |
|  | Regulatory and higher education climate |

### Shaping Current and Developing Professional Identity

#### S*tudents*

Participants discussed identity as a cornerstone that shapes curricula and educational experiences, both positively and negatively. In many professions, students expected their training to look a certain way and had entrenched beliefs about the superiority of biomedical knowledge, hospital-based placements, and a reluctance to deprioritise medical understanding over areas like prevention and out-of-hospital care.

> *“Students that get allocated a community Dietetics placement often feel that it’s the poor part, the kind of less exciting placement compared to the acute settings.”*
>
> Interviewee 6

#### Educator staff

Students’ views and the potential mismatch between the future demands of the role intersected with educators’ identity. The professional identity of the educators in this instance represented their own education experiences, biography and reflection on the changes in professional training over time. Where educators share a preoccupation with a “medical-centric” view of the profession, due to their own training or experiences, it can reinforce the status quo. Alternatively, where educators were exposed to holistic areas of the profession, they emulate their own experiences in their beliefs and teaching. Many participants reflected on the “old days” and how previous exposure, professional experiences and shifting formats of placements equip them to “sell” the value of prevention, community and work-ready capabilities to the students. Interestingly, many of the educators saw it as their role to make the student see the relevance of these features despite a “taskification” of many professions that is outside their control. There were numerous instances of championing innovation within a constrained climate. These examples depended on educators who could connect policy aims to familiar teaching and negotiate change with colleagues.

> *“We were trained in these new paradigms, but I came to [place] and nobody was. I remember doing in-services to try and reshape some of this, and the hostility I experienced.”*
>
> Interviewee 8

#### Pedagogy practices and processes

Educator identity was vital to creativity within the curricula to break boundaries, spread innovation across pedagogical practice and transform student and colleague thinking. The identity centred on a holistic curriculum interwoven with usual regulatory expectations to bolster job readiness. Where educators identified as being supportive of the future-fit elements, they often utilised digital pedagogy, simulation, nontraditional teaching formats and interprofessional learning to challenge thinking and equip students to be professionals beyond what the wider society may associate with the profession.

#### Healthcare systems/ Placement settings

Professional identity was often discussed in the context of wider influences, including placement settings. Participants discussed how healthcare professionals either protect a version of professional identity by upholding ingrained beliefs concerning the primacy given to hospital-based settings, requiring students to “earn their stripes” on the wards, or advocate for more holistic approaches. Lastly, a key professional identity aspect was the role of practice educators and their attitudes towards training the next generation. Although there was no consensus across professions, many participants discussed the challenge of building a consistent education journey for the students and securing commitment from practice educators who are often not fully invested/supported in the education aspect of their duties.

> *“And I suppose it drives that kind of old stigma of you’ve got to earn your stripes when you first qualify in a hospital”*.
>
> Interviewee 31

### The Challenges in Higher Education

#### Higher education climate

The tensions between policy, practice, regulator, student and staff ideals played out in the higher education ecosystem. There is a business mentality in the current climate. Educators felt this impacted their roles. Fundamentally, the organisation requires “bums on seats” and this agenda undercuts innovative curricula. There were insights around organisations stifling quality and scholarly development through staffing allocations, timetabling, teaching and assessment and focusing on marketing taglines over pedagogy development. Core to this was the organisation’s investment, or lack thereof, in equipping educators to enhance learning, buying digital technology and investing in staff. Investment was discussed beyond hiring more specialists and the importance of mentorship and an appropriate space for teams to develop a shared vision was highlighted.

> *“Cyclically, it comes back to the bottom line at university. So, … if we’ve only got 32 hours of teaching time, if we want to do something digitally with a large cohort, then we need to potentially double that time because we need to split the group down…it’s not achievable”*
>
> Interviewee 26

#### Students

Student characteristics also have implications for higher education. There are pressing issues with students’ personal circumstances that influence current and innovative curriculum. Practically, the cost of living is creating difficult situations for students, and many struggle with workload, childcare and travel to meet the programme demands which may be exacerbated if curricula changes are not planned sensitively. Shifting student needs are further highlighted by higher education improving equality, diversity and inclusivity on programmes, which increases access and diversity in the student body in addition to the generic changing nature of the modern student. The incoming generation of modern students have altered preferences, diverse learner needs, and an increasing need for reasonable adjustments. This, coupled with organisational processes that lack agility and students’ appetite for programmes which are outcome-focused, makes championing future-fit curricula challenging.

> *“We have more and more students that have got adjustments in place … so we have to offer an alternative assessment…. and adjustments in place for clinical practice. …We’ve had, we’ve got more and more students with anxiety related and mental health issues.”*
>
> Interviewee 27

#### Healthcare systems/ Placement settings

As higher education attempts to ensure viability, there is a self-perpetuating vision of what programmes should entail. Universities have competing agendas to satisfy regulators, organisational needs, quality assurance audits, societies views of healthcare, the current healthcare system, and students. The current readiness of healthcare to welcome professionals that champion prevention, community and digitally enabled care risks universities being viewed as “second-class citizens” given that hospital-based service models dominate. There is an inflation of expectations of programmes, health systems and professions to cover more duties within the current strained system, meaning higher education dilutes innovative areas of curricula. Despite this, educators who value equipping future-ready graduates’ respond creatively to satisfy contrasting requirements that may not fully align and facilitate innovation. A recurring aspect that improves the realisation of this counterculture is where placement partnerships are well established, have a shared vision/paradigm and both parties feel involved beyond transactional relationships.

### (Mis)alignment of Dominant Views

#### Regulatory and higher education climate

There is a disconnect between planned changes to healthcare and the stakeholders’ readiness to innovate curricula. The dominant views do not give parity to areas that are needed to ensure the sustainability of healthcare. The prevailing views about preparing the workforce largely focus on measurable outcomes, lists of appendices, and medical skills over processes, job-ready capabilities, and non-medical tasks. Disrupting this entrenched view is made difficult as the maturity of future-focused healthcare is variable, and current funding models and tariffs for placements reinforce these prevailing views. In some instances, educators had to down skill students to enter practice settings; however, the opposite was also present, where educators in some areas left things like digital innovation to practice settings as they were progressing rapidly compared to higher education.

#### Placement settings

The current workforce is often dominated by views that position legal protection as a focal point. It was discussed that generally there is a defensive culture and fear of legal fallouts dominating interactions between practice and higher education. Broadly, there remains an insider and outsider relationship between educators and practice, even when good relationships exist. This is against a backdrop of austerity in practice and an overloaded workforce. In some areas, this culminated in experiences of practice that misaligned with future ideals of healthcare.

> *“We have been told by one dietetic manager that if somebody has not done a clinical, a traditional clinical placement, they may be considered not ready to get a band 5 dietetic position”*
>
> Interviewee 29

#### Pedagogy practices and processes

There is fragmentation between how best to prepare students for the workforce. There was a tension between regulatory frameworks, differing views about assessment, and the emphasis of education. Discussions were held around the preoccupation with “skills” and how higher education may be losing the emphasis on “teaching people to think versus teaching to do”. Some participants shared concerns that current levels of proficiency upon graduation were not fit for purpose. On the contrary, some participants felt that curricula are fit for purpose but retained hesitancy about the misalignment of assessment (e.g., a 40% academic pass means you can be fit to practice). Interprofessional learning was highlighted by interviewees as important to maximise university assets and student preparedness. However, not all interviewees felt it was implemented in a way that successfully facilitates meaningful student learning. Some educator champions highlighted how, despite the climate, they were catalysts for creating environments that values work-ready skills (interprofessional communication, telehealth, navigating systems, adaptability, critical thinking), which was noticed by placement providers.

> *“We definitely, as a profession talk about being very supportive and person-centred, but I think the standards and curriculum still has a lot of focus on the biomedical aspects.”*
>
> Interviewee 30

### Placement, Process, and Regulation

#### Regulatory and higher education climate

The final theme centred around the governance and processes related to pre-registration. Participants highlighted that the regulatory framework is the “bottom line” and despite having a commitment to prevention and community, the lists of proficiencies are not explicit in these areas, and the curriculum is overloaded, meaning they are deprioritised. Participants also spoke about the temporal aspect of regulatory framework updates, and many lamented that changes are often reactive and based on legal inquiries or singular political agendas over a systematic mapping of future needs (not for all professions). In a similar vein, the purpose of the regulatory framework was discussed in relation to a future-fit workforce. Many professions highlighted that the role of the framework is to “keep the public safe”, meaning the emphasis of education is achieving a threshold of competence, over nurturing job ready capabilities. The often-convoluted relationship between regulatory and professional bodies was also discussed in how roles, accountability for preparing graduates and mandated curricula may interlink.

#### Placement settings/ Regulatory and higher education climate

The changing format of placements was a consistent feature of the interviews. This centred on the demand for establishing nontraditional placements. The current infrastructure, acceptability, funding tariffs, relationships and regulator rules and processes are established for in-hospital placements. Alternatively, community or non-traditional routes require substantial planning and creativity, which is not captured in educators’ workload models. Even when settings are identified, organisations often need support with the audit process, drawing tariffs and sometimes seeing their own worth in training students. Despite the commitment to shifting care to out-of-hospital, digitally enabled, and prevention-first approaches, the reality is that current services are not mature enough, the placement infrastructure and processes are not in place, and the profession, students and higher education institutions are not supporting the shift as a rule. Despite this, there are numerous instances of partnerships that manage to overcome the status quo.

> *“We have some lecturers who are focused on getting us new placement areas, but sometimes the red tape that you have to go through because you have to go through so many hoops to get there, it’s like, oh, let’s not bother with it, you know?”*
>
> Interviewee 19

#### Students/ Pedagogy practices and processes

The ingrained alignment with medical skills, hospital placements, and assessment to satisfy competency standards directly interacts with the changing learner needs. Students are preoccupied with passing assessments, signing off hours in specific settings and aligning their efforts to outcomes as laid out in the regulatory frameworks. This, coupled with the challenging workload, increasing mental health issues, cost of living challenges and increasing prevalence of reasonable adjustment needs, presents a quandary for educators. Where pedagogical practice encourages horizon scanning, adaptability, transformation, critical thinking, reasoning and learning about context, students struggle to see relevance and are uncomfortable with being stretched. This is difficult to defend for educators, as many colleagues are more aligned with getting students through registration, and the culture in higher education does not quality assure or invest in pedagogical soundness.

## Discussion

The findings show the complex interaction of how shaping professional identity, the challenges in higher education, the misalignment of dominant views and placement processes influence curricula modernisation. These distinct themes are shaped by subthemes across placement settings, pedagogy processes and practices, the healthcare system, regulatory and educational climates and the educators and students themselves.

Professional identity was a key driver of curricula design. The preservation of beliefs of a profession, biographies of educators and expectations of students all influence the modernisation of education. Pearson (2025) has written about the inconsistent and potentially harmful approaches to supervision and how they mould professional identity. Likewise, student exposure and relationship development with practice, educators, and people in community settings are known to influence both identity development and an interest in community careers (Dalton et al., 2023). Within nursing, a recent public health framework hopes to formalise, articulate and increase the responsibility for all the profession, where preventative work can be implicit and assumed to be the responsibly of a specialist group (Waterfall et al., 2026). Across allied health professions, systematic reviews have highlighted that educator identity is shaped by personal experiences, organisation culture and legitimisation of feelings, directly influencing student experiences and preparedness (Alam et al., 2026; Lewis et al., 2023), validating the current findings. Lastly, there is a reluctance in some professions to accept digital as part of their identity due to beliefs about the potential incongruence of care values (Wynn, 2024) and lack of expertise (Abuhammad, 2026), which are being passed on to students. The current research adds to the literature by linking how the professional identity creates a feedback loop hampering the development of future-fit graduates due to the interaction of various structures and actors to maintain the status quo.

The challenges in higher education are noteworthy including diverse priorities, programme sustainability, a throughout-centric mentality, an overwhelmed workforce and the complex needs of modern students. Interestingly, a narrative review of health profession education in the Philippines mirrors much of the empirical data in this research. The authors highlight the challenges across staff burnout, restrictive administrative and regulatory demands, hindered pedagogy and leadership development and distinctive preferences of the modern student (Atento et al., 2025) within the current climate. Currently, the financial pressures lead to an industrialised approach which has a stark impact on education, as been written about previously, corroborating the current findings. Smith (2007) discusses how the conveyor belt approach to education, which is preoccupied with “bums on seats” narrowly conceptualises students and leads to lowering of assessment standards to account for falling completion rates. The processes that drive student attainment are trampled in place of the “commodification of the product” (Smith, 2007). Furthermore, integration of necessary updates to allied health curricula, for example, digital health, requires substantial institutional investments in infrastructure, staff upskilling, updated pedagogy, agile procedural changes, and explicit evaluation of innovation (Emicke et al., 2025), which is fundamental but challenging in the current organisational ways of working.

A key finding from the interviews is how the current system may not prepare graduates to work within the healthcare sector. A recent nursing report verified the potential implications of this, showing that the number of nurses leaving the profession within five years has risen by 56% in six years (Tamburello & Taylor, 2026). The argument to give increased weight in education to portable capabilities is well developed. Given the importance of community-focused personalised care of people with diverse needs, it is a necessity to equip students with cultural competence, which is often de-prioritised over tasks and difficult to teach in coursework-style approaches alone (Valdez, 2025). Howland and colleagues (2024) extend this further and highlight an acknowledgement of features like criticality and problem solving for student preparedness, but also that student, staff, and organisational barriers make this an afterthought in pre-registration. Pearson (2025) notes that equipping nurses to practice is not about transferring knowledge from teacher to student. Likewise, across nursing, there have been conceptual arguments that focusing on equipping nurses with digital competence is unlikely to be acceptable or fruitful given the potential lack of acceptability, meaning there is a need to position practitioner digital critical capability in line with profession values as the bedrock for transformation (Wynn, 2025). Despite international agreement on the need for foundational holistic capabilities like compassion, relational care, systems thinking and digital literacy, they are immature areas of education compared to dominant procedural skills (Luo et al., 2026). Lastly, the preoccupation with biomedical and hospital-centric views creates challenges with modernisation of education. There is an interplay of regulatory narratives and expectations, educators, practice settings, university marketing and student discourses. This complex relationship has been outlined elsewhere in which settings, role models, students, views and educators all shape an implicit sense of what a profession entails (Lewis et al., 2025). There is a need to challenge entrenched ideas on what healthcare involves creating a workforce that can mobilise important changes in healthcare.

### Limitations

The findings represent a good spread of the educator workforce, but the participation of small professions and limited representation of each profession limits inferences that can be drawn about all of pre-registration. Moreover, the interviews were “opt in” meaning there may be a selection bias of certain educators. Lastly, the survey may have been interpreted not as intended and only represents what the cohort say they do, rather than a view of actual practice.

## Conclusion

The current preparedness of the workforce is challenged due to the changing needs of healthcare, the difficult climate, and potential insufficiencies of pre-registration education. The current research identified that educators are innovating and understand the relevance of key aspects of future-fit education, but that they are constrained due to a host of factors across individuals, healthcare, regulation, the student body and university institutions. The findings outline the need for a congruent practice setting, university, student and workforce identity and associated processes due to the evolving professional roles. There is also a need to increase the value on capabilities such as judgement, adaptability and critical thinking across different care settings to improve the readiness of graduates for practice.

## Data Availability

Data is available upon reasonable request from

